# Rethinking Low Back Pain Management: Perspectives from Danish General Practice - A Future Workshop Study

**DOI:** 10.64898/2026.12.15.26370510

**Authors:** Samantha Charmaine Bengtsen, Kristian Damgaard Lyng, Simon Kristoffer Johansen, Janus Nikolaj Laust Thomsen, Morten Høgh

## Abstract

**Background:** Implementing clinical guidelines in the management of low back pain (LBP) in general practice remains challenging. Involving end-users in the development of healthcare services may help identify solutions that reflect the needs and realities of clinical practice. However, little is known about how healthcare professionals themselves envision improvements to LBP management.

**Objective:** To explore healthcare professionals’ suggestions for improving LBP management in Danish general practice and the barriers and facilitators underpinning these proposals.

**Methods:** A qualitative study involving six Future Workshops with 40 healthcare professionals working in Danish general practice. Participants reflected on current practice and collaboratively developed proposals for future improvements. Audio-recorded discussions and written materials were analysed using reflexive thematic analysis.

**Results:** Participants described fragmented care pathways, limited consultation time, financial constraints and competing patient expectations as challenges to delivering recommended care. Rather than advocating additional medical interventions, they proposed organisational and societal changes to support more coordinated, accessible and active LBP management. Suggested improvements included structured care pathways, interdisciplinary collaboration and redistribution of responsibilities across healthcare professionals and sectors. Participants emphasised patient education and self-management support beyond consultations, alongside national awareness campaigns, school-based education and workplace involvement. These proposals reflected a vision of shared responsibility for LBP management beyond healthcare.

**Conclusion:** Healthcare professionals envisioned improvements to LBP management primarily through organisational restructuring, coordinated care and broader societal involvement rather than expanded medical treatment. These perspectives identify potential directions for developing future care models and solutions for LBP management.

## 1. INTRODUCTION

Low back pain (LBP) is the leading cause of years lived with disability globally, affecting an estimated 635 million people in 2023, with prevalence projected to increase in the coming decades (1). In Denmark, LBP is a major public health concern, contributing substantially to healthcare utilisation, sickness absence, disability, and early retirement, with associated societal costs exceeding EUR 5,35 billion (DKK 40 billion) annually in direct healthcare expenditures and productivity losses (2–4).

National and international clinical guidelines consistently recommend maintaining usual activity, patient education, and self-management, while discouraging routine imaging and opioid treatment in the absence of clear clinical indications (5–7). Existing guidelines further emphasise a biopsychosocial approach to LBP management, promoting patient self-management and active involvement in care (8–10). Despite broad agreement across clinical guidelines, implementation of the guidelines in routine practice remains challenging (8,11). An evidence-practice gap persists, with low-value interventions such as diagnostic imaging, and opioids remaining common despite guideline recommendations (8,12). Furthermore, many patients are referred to secondary care before receiving recommended first-line management within primary care (11,13).

Previous research suggests that implementation of guideline-concordant care is challenged by several interacting factors, particularly time constraints and patient expectations, which have been identified as key barriers to best-practice LBP management in Danish general practice (8,14,15). While these previously mentioned studies have improved our understanding of barriers to evidence-based management, less is known about how healthcare professionals themselves understand and navigate these barriers in everyday clinical practice. As the ones responsible for delivering care, they routinely encounter the mismatch between guideline recommendations, organisational constraints, patient expectations, and available resources (16,17). Consequently, healthcare professionals may possess unique, contextualized insights into, not only why evidence-based care can be difficult to implement, but also on which barriers exist which may inhibit change and how to overcome these in everyday routine practice (16,17). Involving health professionals early in the development of potential improvements via Future Workshops, may draw upon the tacit and latent knowledge of health professionals to generate solutions that are grounded in their lived experiences, everyday clinical practices and are easily integrated into everyday routines and workflows (18). Thus, obtaining the health professionals insights and visions for possible treatment solutions, may inform future implementation efforts and the delivery of high-value care for people with LBP (19).

The aim of this study is to explore the insights and visions of healthcare professionals’ suggestions for improving the management of low back pain in general practice through Future Workshops and to describe the barriers and facilitators underpinning these proposed improvements. This study focuses on patients presenting with low back pain in general practice, where serious pathology requiring urgent investigation or specialist management is not the primary focus.

## 2. METHOD

### 2.1 Study design

This study applied a qualitative descriptive design informed by participatory approaches, using Future Workshops (FW) (20,21) as the methodological framework for data collection and reflective thematic analysis (22,23) as a method for informing the data analysis. We planned and conducted six workshops with general practitioners (GP) and non-medical staff working in general practice. Data consisted of audio-recorded participant discussions and workshop materials generated throughout the workshops. Data consisted of audio-recorded participant discussions and written workshop materials, including post-it notes, workboards, and action plans. This study is reported in accordance with the Standards for Reporting Qualitative Research (SRQR) (24).

### 2.2 Ethical considerations

This study did not require approval from the National Committee on Health Research Ethics (25). All participants provided informed consent prior to participation. Participation was voluntary and participants could withdraw at any time without consequence. Data were pseudonymised by removing identifiable information from transcripts and workshop materials. Participant characteristics (e.g., age, sex, years in practice, and workplace location) were collected and managed using REDCap electronic data capture tools hosted by Aalborg University. Audio recordings, transcripts, and workshop materials were stored on secure Aalborg University servers and handled in accordance with the General Data Protection Regulation (GDPR) and institutional data protection policies to ensure confidentiality.

### 2.3 Participants

Eligible participants were healthcare professionals working in Danish general practice, including GPs, GP trainees, non-medical staff, like e.g. nurses, secretaries and chiropractors. Non-medical staff were included to capture perspectives on the organisation and delivery of care within general practice. Participants were recruited using a multimodal recruitment strategy through invitations distributed in general practice clinics, by e-mail, and through direct messages via social media (LinkedIn) (26). Recruitment targeted practices across four Danish regions (Capital Region of Denmark, Central Denmark Region, North Denmark Region, and Region Zealand) to ensure variation in perspectives and experiences across practice settings. Recruitment was restricted to four of five regions due to funding restrictions.

GP’s and GP trainees were compensated according to established remuneration rates funded through regional continuing medical education funds, whereas other participant groups were not compensated due to funding restrictions.

### 2.4 Patient and public involvement

As this study aimed to co-design potential improvements to low back pain management within general practice, the workshops involved healthcare professionals working in general practice. Patients and/or members of the public were not involved in any part of this study.

### 2.5 Future Workshop design and material

The future workshop method was used as described by Vidal and Apel (20,21). FW is a participatory approach for democratic problem solving that enables participants engage in dialogue, critically reflect on current practice and collaboratively develop ideas for change. The method was chosen because the study aimed to generate both context-specific insights into barriers and facilitators influencing current LBP-management and participant-driven visions for future improvements.

The Future Workshop method consists of five phases (figure 1): preparation, critique, fantasy, implementation, and follow-up (20,21). The preparation phase was conducted by the research team and involved the development of workshop materials, participant recruitment, and practical planning. A pilot workshop was conducted to refine the workshop materials, validate the case vignette, and optimize the workshop procedure. Based on feedback from the pilot workshop, adjustments were made to the workshop timeline and facilitation process to improve flow and participant engagement. The pilot workshop also enabled testing and refinement of the action boards and action plans used during the workshops.

**Figure 1.**
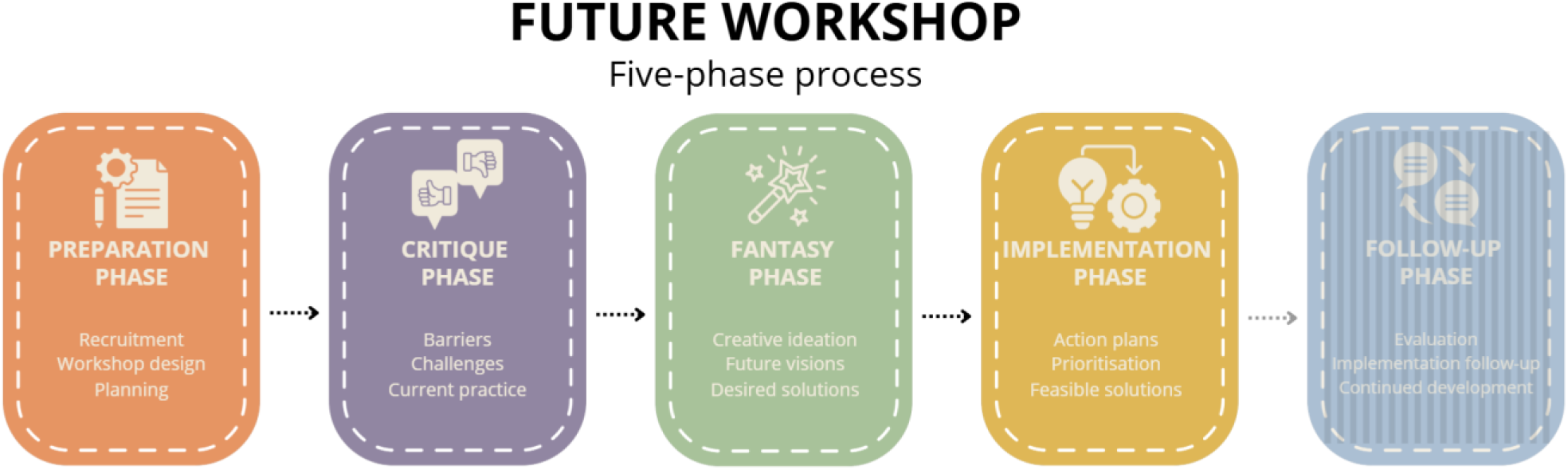
Overview of the original five-phase Future Workshop methodology. The present study included the preparation, critique, fantasy, and implementation phases. The follow-up phase is shown in grey as it was not included in the study.

Each of the six workshops was scheduled as three-hour sessions consisting of the critique, fantasy and implementation phase. These phases enabled participants to identify barriers and facilitators, develop future-oriented solutions, and translate selected ideas into concrete actions.

Following completion of the analysis, participants were invited to online feedback meetings where preliminary findings were presented and discussed. Fifteen participants attended across three meetings and broadly agreed that the findings reflected the issues, discussions, and priorities raised during the workshops. No major objections to the interpretation of the findings were identified. The feedback meetings were not included as part of the data collection or analysis. The follow-up phase was considered beyond the scope of the present study.

#### 2.5.1 Procedure

The lead researcher (SCB) is a physiotherapist with eight years of clinical experience from private practice and experience facilitating workshop-based research. SCB facilitated all workshops, reviewed all transcripts against the audio recordings, and led the analytical process. Analytical decisions and theme development were continuously discussed with the co-authors to challenge interpretations and support reflexivity.

The workshops took place between November 2025 and March 2026 at six locations in Denmark. Workshop materials, including the case vignette, action boards, and action plans, were developed in collaboration with the author group and refined through pilot testing. A standardised facilitation procedure was used across workshops to ensure consistency between sessions.

During the critique phase, participants used the case vignette and workboards to identify barriers and facilitators. To facilitate the transition into the fantasy phase, brief ideation exercises and inspiration cards were used to stimulate creative thinking and support the development of future solutions. During the implementation phase, participants developed at least two action plans aimed at translating proposed solutions into feasible actions.

#### 2.5.2 Workboards

Workboards were developed to guide participants through each workshop phase (Figure 2). During the critique phase, workboards were structured around predefined actors involved in LBP management in general practice. In contrast, the fantasy and implementation phases used more open-ended workboards that allowed participants to organise ideas freely. Participants also used colour-coded post-it notes to record and organise ideas throughout the workshops.

**Figure 2.**
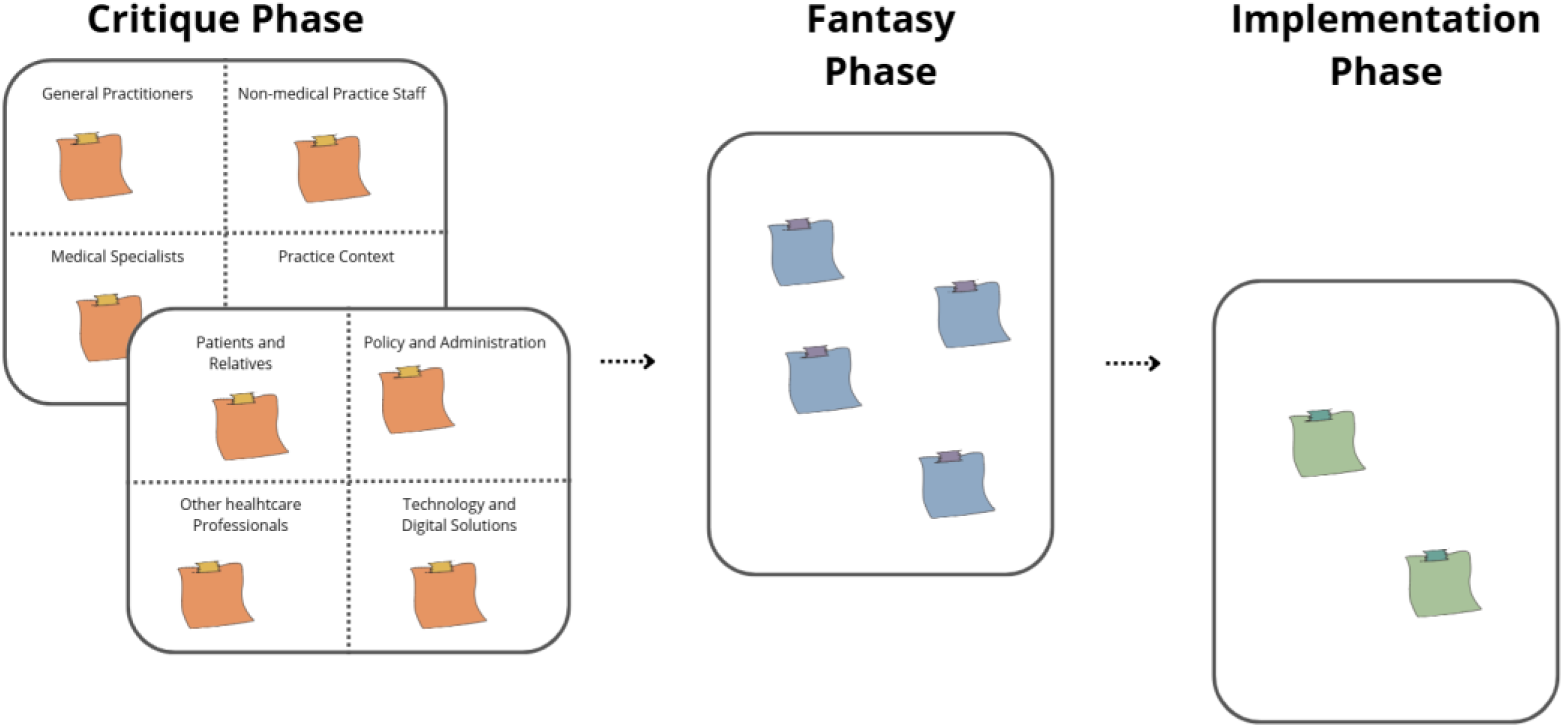
Examples of the workboards used throughout the Future Workshops. Structured actor-oriented workboards were used during the critique phase, whereas more open workboards were used during the fantasy and implementation phases to support idea development and action planning.

#### 2.5.3 Case vignette

We constructed a clinical data-driven case vignette (Appendix 1) to illustrate how a patient with LBP might typically present in general practice, acknowledging that this scenario represents one of many potential clinical trajectories. To ensure clinical realism, the vignette was informed by findings from an unpublished survey (*n* = 275), incorporating the most frequently reported patient characteristics and challenges from the survey data. The vignette was tested during a pilot workshop to assess its relevance, clarity, and suitability for the workshop format, and minor adjustments were made prior to data collection based on feedback from pilot participants.

#### 2.5.4 Inspiration cards

Inspiration cards were developed to facilitate idea generation during the fantasy phase (Figure 3). A total of 28 cards containing pictograms were available to participants. The cards represented a broad range of concepts, settings, objects, professions, technologies, activities, and societal elements, and were not limited to topics directly related to low back pain management. Their purpose was to encourage participants to think beyond existing structures and stimulate creative associations that could inspire new ideas (27,28).

**Figure 3.**
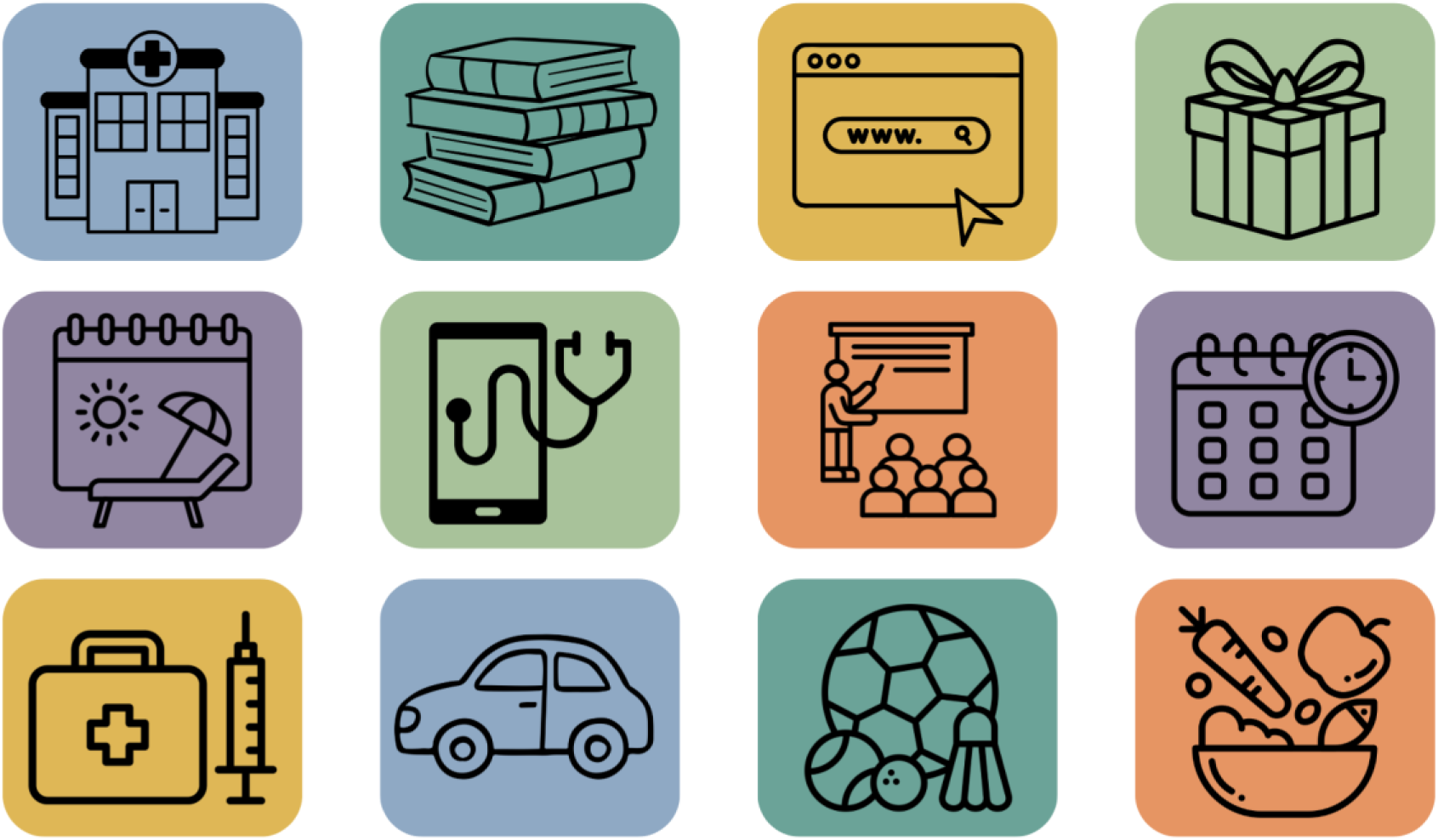
Examples of inspiration cards used during the fantasy phase. The cards contained pictograms representing healthcare-related and unrelated concepts to encourage creative associations and thinking beyond existing clinical practices.

#### 2.5.5 Action plans

An action plan template (Appendix 2) was developed to support the implementation phase and help participants translate proposed solutions into concrete actions by considering resources, impact, and responsibilities across multiple levels of practice.

#### 2.5.6. Ideation warm-up exercise

Participants were introduced to two brief fantasy exercises developed by the research team to facilitate the transition from the critique phase to the fantasy phase. In the first exercise, participants were given two minutes to list as many objects associated with general practice as possible, with an emphasis on rapid idea generation rather than reflection. In the second exercise, participants were given two minutes to identify alternative uses for a stethoscope beyond its conventional clinical purpose. The exercises were designed to reduce self-censorship, encourage participants to move beyond established ways of thinking, and stimulate divergent thinking prior to developing future-oriented solutions.

#### 2.5.7 Data collection

Two types of data were collected during the workshop sessions. The primary data consisted of audio recordings of the discussions; each group had an Olympus WS-853 digital recorder placed at their table. The secondary data were the post-it notes on workboards and concrete action plans generated and written by the participants during the sessions. These materials were subsequently transcribed into a Word document for inclusion in the dataset. The audio recordings were imported to Transcriber, a secure transcription platform provided by Aalborg University, and transcribed via the software. The transcriptions were reviewed and adjusted before analysis by SCB. Text from the Post-its and action plans were transferred to an encrypted server, to be analysed afterwards.

### 2.6 Data analysis

Data were analysed using Reflective Thematic Analysis as described by Braun and Clarke (22,23), drawing on published worked examples to support the analytic process (29,30). Reflective Thematic Analysis was chosen because it recognises the active role of researchers in interpreting data and developing themes through reflexive engagement with the dataset and goal free analysis (23). NVivo (version 15) was used to support data management and organisation throughout the analytic process.

Lead researcher (SCB) familiarised herself with the complete dataset through repeated listening to audio recordings, review of workshop materials, and the preparation of workshop summaries. These summaries were used throughout the analysis to support reflection on emerging patterns and themes. Two other authors (MH, KDL) independently reviewed selected parts of the dataset, including post-it notes, action plans, and workshop summaries. Initial impressions and reflections were discussed within the research team.

Each workshop was treated as a separate unit of analysis. Following transcription and coding of individual workshops, patterns across workshops were reviewed to explore similarities and differences in participants’ perspectives. After coding all six workshops, codes were consolidated into broader patterns of meaning across all workshops, and the dataset was subsequently analysed during theme development.

SCB conducted the primary coding of all workshop transcripts and led the subsequent analytic process. Post-it notes and action plans were coded separately by MH, and these interpretations were compared with the developing analysis to explore convergence and divergence across datasets. Through iterative engagement with the data, codes were progressively grouped into broader patterns of meaning and candidate themes. Discussions with SB, MH and KDL focused on challenging assumptions, exploring alternative interpretations, and refining relationships between codes and themes.

Preliminary themes were developed and reviewed through multiple rounds of analysis and discussion involving SCB, MH, KDL, and SKJ. These discussions contributed to the refinement, merging, and separation of themes, strengthening their coherence and analytical richness. The final abstraction, naming, and presentation of the themes were conducted by SCB.

## 3. RESULTS

Of the 47 healthcare professionals who registered for the workshops, 40 participated. Participants represented 16 municipalities across four of the five Danish regions. Participant characteristics in Table 1.

**Table 1.** Participant characteristics (n = 40). Non-medical staff included one nurses, two medical secretaries, one healthcare assistant and one chiropractor.

| **Characteristic** | **Value** |
|---|---|
| General practitioners, n (%) | 24 (60%) |
| GP-trainees, n (%) | 11 (27.5%) |
| Non-medical staff, n (%) | 5 (12.5%) |
| Female, n (%) | 32 (80%) |
| Age, mean (SD) | 49.5 (± 12.3) |
| Years in practice, mean (SD) | 13.0 (± 10.3) |

### 3.1 Results of data analysis

We identified six themes with a total of 14 sub-themes (Figure 4). Collectively, the themes described possibilities for improving the management of LBP in general practice and highlighted the barriers and facilitators shaping these proposed improvements.

**Figure 4.**
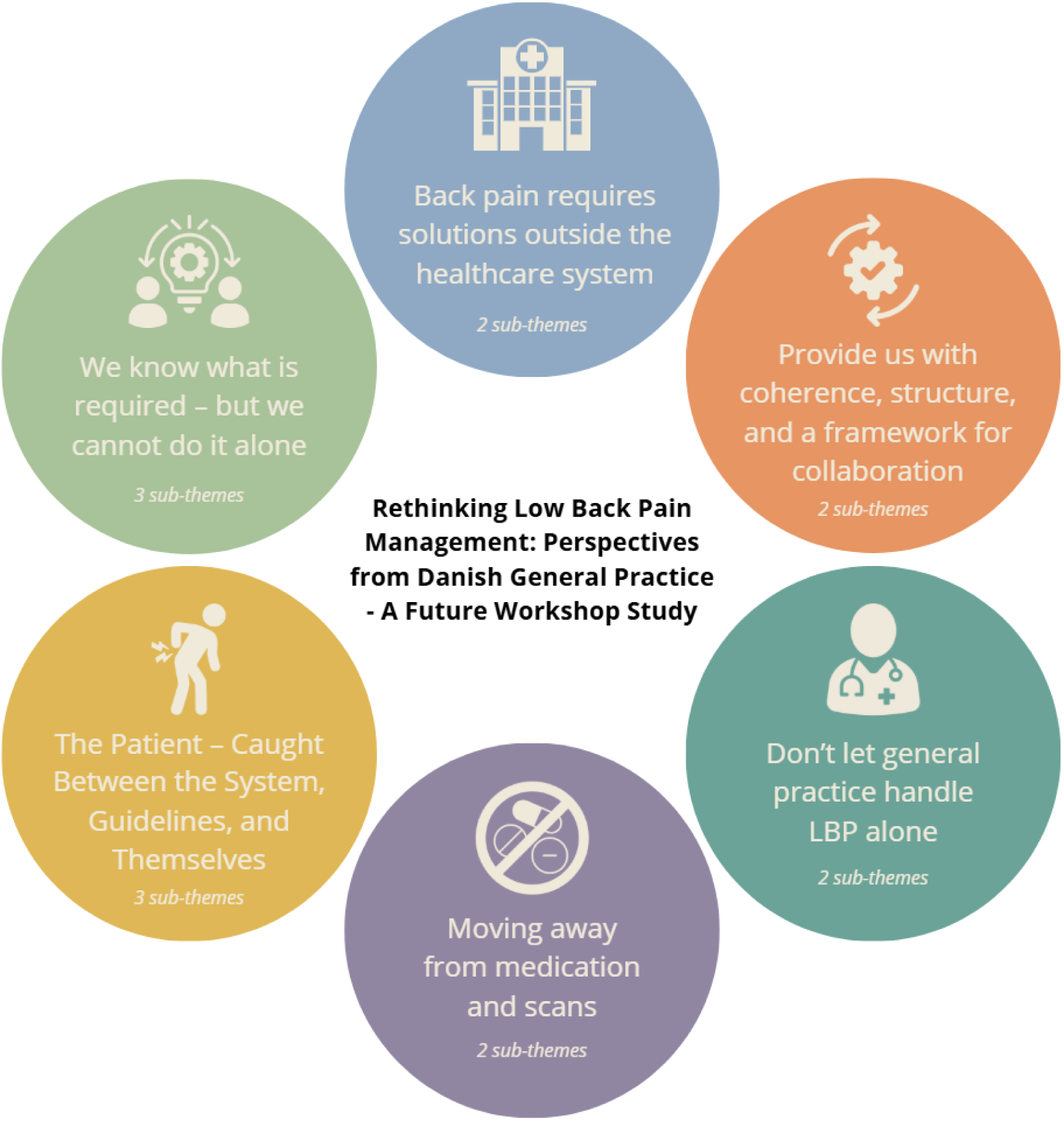
Thematic map illustrating the six themes and 14 sub-themes generated from the Future Workshops. The themes capture healthcare professionals’ perspectives on current challenges and potential future directions for improving low back pain management

### 3.2 Theme 1: Back pain requires solutions outside the healthcare system

This theme reflects the participants’ view that the management of LBP can’t be addressed by the healthcare system alone. Across the workshops, LBP was described as a societal issue in shaped by factors operating long before individuals enter the healthcare system and extending beyond the clinical consultation. Participants repeatedly argued that responsibility for improving LBP outcomes should be shared across educational institutions, workplaces, public authorities, and the wider community.

#### Sub-theme 1.1: Improving public understanding of back pain

Participants frequently described a lack of public understanding of back pain as a fundamental challenge. They argued that misconceptions about pain, movement, and injury often developed early in life and contributed to unhelpful beliefs and expectations later in adulthood. Many felt that education about the body, physical activity, and back pain should begin long before individuals encounter healthcare services.

> ***GP 4 Workshop 6:*** *Education, specifically early primary school education regarding a healthy back. And, also covering working postures and similar topics early on in primary school. This might tie in somewhat with physical education.*

> ***GP 1 Workshop 6:*** *It could be included in the physical education syllabus, specifying that this should actually be a mandatory part of their PE instruction.*

Participants also highlighted the need for greater public awareness of back pain and the resources available to support self-management, suggesting that improved knowledge could help reduce anxiety and unrealistic expectations regarding imaging, treatment, and recovery.

> ***GP 8 Workshop 6:*** *I’ve focused on a more national perspective regarding these benign chronic pain conditions. […] If there were a broader understanding of how limited our actual options are, in terms of both medication and diagnostic imaging. That’s what I’d like to see, that it wouldn’t fall on ME every single time with every patient, but rather that this was something addressed on a national level.*

#### Sub-theme 1.2: Workplaces play a key role in living with back pain

Participants frequently identified the workplace as a crucial factor in the management of LBP. Physically demanding occupations were often described as particularly challenging, especially when opportunities for modified duties or workplace accommodations were limited. According to participants, some individuals felt compelled to take sick leave because continuing work became difficult, while others gradually disengaged from the labour market when employment was no longer perceived as compatible with persistent pain.

> ***GP 5 Workshop 2:*** *I can certainly understand them. There is immense pressure at their workplace. And the only way to get time off is by saying that “I am sick”.*

Participants emphasised that the absence of workplace accommodations could turn manageable back pain into an inability to remain at work, making sick leave a consequence of insufficient workplace flexibility rather than pain alone.

> ***GP 4 Workshop 4:*** *I’ve noted a lack of job reassignment options. People aren’t being reassigned; they just end up on sick leave. There’s a lack of willingness to listen. If you’re suffering from stress, you can sometimes get accommodations, but generally, there isn’t much help to be had from anyone.*

### 3.3 Theme 2: Provide us with coherence, structure, and a framework for collaboration

This theme reflects participants’ frustration with fragmented patient pathways for people with LBP. Across the workshops, participants described considerable variation in available services, differences in access to care, inconsistent treatment approaches, and challenges in collaboration across sectors and professions. Together, these factors contributed to a perception that responsibility for the management of LBP was often unclear and that patients were left to navigate a fragmented system with limited coordination between actors.

#### Sub-theme 2.1: Fragmented patient pathways create uncertainty about responsibility

Participants described considerable frustration with navigating a system characterised by variation and inconsistency across municipalities, regions, and healthcare providers.

> ***GP 4 Workshop 4:*** *One of the things that came up a lot is the lack of available services. Essentially, we don’t have a good offering for them. There are no good online programs, and there are no comprehensive care packages. Unlike what exists for so many other chronic conditions.*

Differences in available services, access to care, and treatment approaches made it difficult for participants to identify appropriate referral options and guide patients through coherent care pathways. As a result, participants often felt uncertain about which services were available, which providers could be relied upon, and how best to support patients following consultations in general practice.

> ***GP 8 Workshop 6:*** *I’ve suggested sending out more promotional material regarding these municipal services. Both so that citizens become more aware of what is available to them, and so that doctors are better reminded of the services on offer. And it isn’t always easy to look up where a suitable service can be found, since it differs from place to place.*

This uncertainty was perceived to contribute to fragmented pathways and, in some cases, frustration among both patients and healthcare professionals.

> ***NMS 4 Workshop 3:*** *These patients can be extremely frustrated that nothing has been done. However, it can be difficult to keep track of what they have previously been told elsewhere.*

Diagnostic imaging emerged as a concrete example of broader uncertainties regarding responsibility and ownership of patient pathways. Participants described how patient’s expectations for imaging were often shaped not only by the patients themselves but also by other healthcare professionals, private health insurance, and specialist services. At the same time, the participants reported frustration with managing findings and follow-up from investigations they had not initiated themselves. For many participants, the challenge extended beyond the scans themselves and reflected a broader lack of clarity regarding who was responsible for decisions, communication, and follow-up throughout patient pathways.

> ***GP 3 Workshop 4:*** *There’s the aspect that you can do it if you have enough money, but also the fact that if you have health insurance, you expect to see a doctor to get a referral. However, even if we don’t believe there is a medical indication, the private sector might think otherwise. And I find that really annoying.*

#### Subtheme 2.2: Collaboration requires more than good intentions

Participants consistently highlighted interdisciplinary collaboration as essential for improving patient outcomes. However, they experienced collaboration between general practice, physiotherapists, chiropractors, municipal services, and other actors as inconsistent and often dependent on local relationships rather than formal structures. Differences in professional approaches, limited communication, and uncertainty regarding one another’s roles were described as barriers to coherent care. Physiotherapists were frequently discussed as an example of these broader challenges, with participants describing considerable variation in treatment approaches and uncertainty regarding the care patients received following referral.

> ***GP 3 Workshop 2:*** *I’ve written down: what constitutes a good physiotherapist? Who should patients be referred to? Because I feel there are huge differences in the treatment patients receive from different physiotherapists. And how do we navigate this?*

> ***GP 2 Workshop 1:*** *And I would really like for all physiotherapists to be good at treating back issues. Sometimes I refer patients to a physio, but they come back saying it hasn’t had any effect. So they ask me, “Do you know anyone who’s actually good? Is there anyone who really knows their stuff?” And I honestly don’t know.*

Alongside these concerns, participants frequently referred to existing models from other areas of healthcare as examples of how more coordinated pathways could be organised. Structured rehabilitation programmes and clearly defined care pathways were viewed as illustrations of how collaboration could be strengthened and responsibilities made more transparent.

> ***GP 7 Workshop 2:*** *We were just discussing how the municipalities offer rehabilitation programs for diabetes and COPD, and…well, for elderly women with osteoporosis. There’s absolutely no money to be made in that area, yet they still have classes and structured programs. But if you could keep those slightly younger people in the workforce…why doesn’t the municipal health centre have a program for back pain?*

### 3.4 Theme 3: Don’t let general practice handle LBP alone

This theme reflects the participants’ perception that general practice is increasingly expected to play a central role in managing patients with LBP, while the existing frameworks and resources are viewed as inadequate. Across the workshops, questions were therefore raised regarding both the organization of work in general practice and whether general practice should bear this responsibility alone at all.

#### Sub-theme 3.1: Time, resources, and organization

Participants repeatedly described consultation time and organisational limitations as major barriers to delivering recommended care, noting that the constraints of general practice limit their ability to engage in patient education, expectation management, and self-management support. It was particularly highlighted that a large portion of the consultation is often spent addressing requests for diagnostic imaging or medical treatment, leaving limited time for the interventions the participants themselves consider central. Participants therefore described a mismatch between what they considered important components of care and what they felt able to deliver within the constraints of routine consultations. Many questioned whether existing structures allowed them to consistently deliver the quality of care they wished to provide.

> ***GP 4 Workshop 6:*** *If you look at the clinical pathway description - at the point of initial contact - you are required to conduct an extended medical history, perform a clinical examination, and provide patient education. You must explain that spontaneous improvement often occurs, encourage the patient to remain as active as possible, and emphasize the importance of staying at work. You also need to inform them about all warning signs and “red flag” symptoms, direct them to online self-help resources, consider referring them elsewhere, and provide them with an app. […] Furthermore, if you prescribe painkillers, you must explain how to take them. If the patient has nerve root compression, you need to inform them about that as well. […] Then you have to document the encounter in the medical record - for which you are allotted 15 minutes. But often, patients have their own questions or other agendas. Consequently, the whole process completely falls apart, and the quality of care suffers.*

#### Sub-theme 3.2: Who should take on the task?

Participants described uncertainty regarding the role of general practice when recommended care primarily consisted of reassurance, self-management support, and rehabilitation rather than medical treatment. This led to broader discussions about responsibility, competencies, and the most appropriate organisation of care.

> ***GP 3 Workshop 1:*** *Looking at your guidelines, it seems we don’t really have a role. We aren’t supposed to administer medication. We aren’t supposed to provide treatment. We aren’t supposed to perform scans. So, what is it that we actually do?*

Underlying these discussions was a perception that the management of LBP requires contributions from multiple professions and sectors. Participants therefore questioned whether general practice should remain the primary setting for managing these patients throughout their entire pathway or whether responsibility should be distributed more broadly across healthcare professionals, services, and sectors.

> ***NMS 4 Workshop 3:*** *Well, the idea is that when patients present with back pain, they should be kept out of the GP’s office. They should be referred to physiotherapists, chiropractors, or other capable partners - people who can actually do something about it, unlike what we in general practice can do.*

> ***GP 8 Workshop 6:*** *It could also save a lot of money if patients could go directly to a physiotherapist with a public health subsidy. That way, they would be with the physiotherapist from the start, rather than beginning with us only to end up with them anyway. And, in a bit of a reversal of the usual order, perhaps it should be the physiotherapists who refer patients to us.*

### 3.5 Theme 4: Moving away from medication and scans

This theme reflects participants’ views on what constitutes effective management of LBP. Across the workshops, participants advocated a shift away from medication, diagnostic imaging, and other passive treatment approaches towards interventions that support activity, self-management, and patient understanding. Participants repeatedly emphasised that improving outcomes required a shift in focus from identifying pathology to helping patients manage and live with their symptoms.

#### Sub-theme 4.1: Active management rather than passive solutions

Participants consistently described exercise, movement, patient education, and self-management as central components of effective LBP management. In contrast, medication, diagnostic imaging, and other passive treatment approaches were frequently portrayed as less helpful for improving long-term outcomes. Across the workshops, participants characterised effective care as supporting patients in understanding their symptoms, remaining active, and developing confidence in managing their condition.

> ***GP 4 Workshop 4:*** *And I find it difficult when we refer someone for rehabilitation, and then they come back saying, “Well, I’ve been to rehab.” “What did you do?” “I had laser treatment and a massage, that sort of thing.” “But did you do any exercises at home?” “No.”*

> ***GP 1 Workshop 5:*** *I’ve noted that if someone presents more than twice with back pain, perhaps not just pain in general, they should receive some form of patient education provided by the municipality. Covering topics like what pain is, how the musculoskeletal system works…that sort of thing.*

#### Sub-theme 4.2: Active care requires support beyond the consultation

Participants recognised that active management often requires ongoing support that extends beyond the consultation itself. They highlighted the importance of providing patients with access to credible information, education, exercise guidance, and resources that could reinforce key messages delivered during consultations. Participants viewed such support as an important supplement to clinical encounters and as a means of helping patients take a more active role in managing their condition.

> ***GP 8 Workshop 6:*** *I would really like to have a leaflet to give to these patients, explaining what this condition actually is. […] So that I can hand them something to take home. The care pathway could also be outlined in it, which would help them better understand why I don’t refer them for an MRI right away […] I feel it would be really helpful to be able to say that this is the established protocol - that it’s a requirement from higher up and, furthermore, that it’s perfectly fine, as they can read for themselves that this is the standard approach.*

Participants also described the value of involving physiotherapist who have expertise in exercise, rehabilitation, and patient education, recognising that successful implementation of active management often depends on contributions from multiple healthcare professionals and support mechanisms.

> ***GP 1 Workshop 4:*** *I think it would save us resources if people could simply go to their physiotherapist, say “I have back pain,” and get a program. Then, if things still didn’t improve, or if the physiotherapist was unsure, they could come to us.*

### 3.6 Theme 5: The Patient – Caught Between the System, Guidelines, and Themselves

This theme reflects participants’ perception that patients with LBP often find themselves caught between the structures of the healthcare system, clinical recommendations, and their own needs, expectations, and life circumstances. Across the workshops, participants described how managing LBP extends beyond addressing pain alone and requires patients to navigate financial barriers, competing expectations, uncertainty, and the consequences of living with persistent symptoms.

#### Sub-theme 5.1: When the system becomes a barrier

The participants found that financial circumstances often limit patients’ ability to follow recommended treatment plans. Costs associated with physiotherapy, chiropractic care, exercise programs, and other services were described as significant barriers, particularly for patients with limited financial resources. At the same time, absence from work due to treatment or illness was highlighted as an additional burden for some patients. As a result, patients were not always able to follow the treatment pathways that healthcare professionals considered most appropriate.

> ***GP 1 Workshop 2:*** *We lack a treatment option that doesn’t require out-of-pocket payment. We can provide treatment or make referrals for almost anything else, but when it comes to back pain, we have absolutely nothing to offer. Patients end up going to a physiotherapist repeatedly, but they don’t really feel like it’s making much of a difference. But that’s because they aren’t willing to pay for enough sessions to keep at it long enough…Everything we tell them is correct, but they don’t stick with it long enough, so they conclude that it doesn’t work. Then they say, “You told me that last time, too, and it didn’t work.”*

#### Sub-theme 5.2: When expectations clash with recommendations

Participants frequently described consultations as a balancing act between patient expectations and guideline recommendations. Many experienced tension when patients requested diagnostic imaging, stronger pain relief, or clear diagnostic explanations, while recommended management emphasised activity, self-management, and reassurance. Participants described these situations as particularly challenging because they often felt responsible for meeting patients’ needs while simultaneously adhering to recommendations they believed represented good clinical practice.

> ***GP 2 Workshop 4:*** *I’ve noted here that it’s difficult for patients to grasp that diagnostic imaging is rarely beneficial. Because they often come in saying, “I want a scan, right?” Well, why? They’ve heard it from others. It’s just what they’re supposed to do now!*

Pain medication was highlighted as a particularly difficult area. Participants described situations in which patients expected stronger pain relief despite limited evidence-based treatment options. In these situations, participants often experienced a conflict between addressing patients’ immediate concerns and promoting management strategies that aligned with guideline recommendations. According to participants, this tension frequently complicated communication, treatment decisions, and expectation management during consultations.

> ***GP 5 Workshop 5:*** *A great deal of this concerns the patient’s expectations or demands to be pain-free - right here and now. They want a solution they can “consume”, whether it’s a pill, a scan, or something else. There are also cultural differences at play regarding what it actually means to “go to the doctor”. For instance, the expectation that you must undergo a certain number of scans, or something similar, before any real action is taken. Then there is the reaction this trigger in us, a sense of powerlessness, or just fatigue.*

#### Sub-theme 5.3: Living with pain

The participants described how managing LBP involves more than just physical symptoms. Psychological, social, occupational, and personal circumstances were frequently highlighted as elements influencing patients’ experience of pain and their ability to manage it. Participants noted that many patients struggled to accept ongoing symptoms, uncertainty, and the absence of a clear explanation for their pain. According to participants, this uncertainty could create frustration for both patients and healthcare professionals and complicate efforts to support long-term self-management.

> ***GP 4 Workshop 5:*** *There’s so much to it. How are you actually doing? Why is your body giving you trouble right now? Are things good at home? Have the kids grown up? Is your husband a complete idiot? Or is it your colleagues? There’s something else going on here. It’s not just your back; it just manifests in your back. We need to look somewhere else entirely. I think it’s also important to start viewing things through that kind of lens.*

### 3.7 Theme 6: We know what is required – but we cannot do it alone

This theme reflects participants’ suggestions on how the management of LBP can be improved in a realistic and sustainable manner. Across the workshops, there was strong consensus regarding the need for better continuity of care, increased patient support, greater emphasis on self-management, and strengthened prevention and education. At the same time, participants emphasized that many of the proposed solutions extend beyond the direct control of general practice and require contributions from the wider healthcare system, municipalities, workplaces, and society.

#### Sub-theme 6.1: Better care pathways require better organization

Participants repeatedly called for more structured and coordinated pathways for people with LBP. Existing programmes for chronic conditions such as diabetes and COPD were frequently highlighted as examples of how care could be organised more systematically. Participants envisioned clearer pathways with stronger links between general practice, municipalities, rehabilitation services, and other relevant healthcare professionals, allowing patients to access appropriate support without navigating fragmented services or out-of-pocket costs.

> ***GP 4 Workshop 5:*** *I would like to train more non-medical staff to care for patients with musculoskeletal conditions, so that we can teach our staff to assist us with this very large patient group. It is not a task that is exclusive to doctors.*

#### Sub-theme 6.2: Supporting the patient between consultations

Participants emphasised the need for support extending beyond face-to-face consultations. Proposed solutions included educational materials, digital resources, exercise guidance, and national platforms providing evidence-based information about back pain. Such resources were viewed as tools for supporting patient education, self-management, and follow-up while simultaneously reducing pressure on general practice. Participants also highlighted the potential role of digital technologies, including AI-supported tools, to improve access to information and provide ongoing support throughout the patient pathway.

> ***GP 4 Workshop 6:*** *I did write that I really believe this AI process could be integrated into our electronic health record system. So that information could also be shared with the patient, and that it could span the entire healthcare sector, allowing us to stay up to date on what is happening across different locations.*

#### Sub-theme 6.3: Public awareness as part of the solution

Participants argued that improving LBP outcomes requires action beyond healthcare services. National information campaigns were frequently proposed to improve public understanding of back pain and reduce misconceptions surrounding imaging, treatment, and recovery. Workplaces were highlighted as important settings for supporting job retention and accommodating employees with back pain, while schools and vocational education programmes were viewed as opportunities to promote knowledge about movement, health, and physical demands earlier in life. Collectively, these proposals reflected a shared belief that LBP should be addressed as a societal challenge rather than solely a healthcare problem.

> ***NMS 5 Workshop 3:*** *This was supposed to be on a national level. I remember that when I was a child, they would show these kinds of commercials. And sometimes they’d feature something like informing people about changes in the law, or updates within a specific professional field, or something like that. They could do a short spot for that “OBS” segment, which aired right after the news. Informing people about LBP and the management for it.*

## 4. DISCUSSION

This study explored perspectives on improving the management of LBP in Danish general practice and the barriers and facilitators underpinning these proposals. We identified six themes. Overall, LBP is seen as a complex challenge extending beyond both the consultation room and the healthcare system itself. Although participants shared a common understanding of what constitutes effective management of LBP, they perceived current care pathways as fragmented, insufficiently coordinated, and poorly aligned with the principles they considered central to high-quality care. Consequently, participants proposed structured care pathways inspired by existing programmes for chronic conditions, greater interdisciplinary involvement, digital solutions and national awareness campaigns and educational initiatives targeting the broader society.

### 4.1 Agreement on future directions and implementation of LBP care

Our participants demonstrated a high level of agreement regarding how the management of LBP could be improved. Similar findings have been reported among Australian GPs, who broadly agreed with evidence-based standards for LBP management but described organisational, financial, and contextual barriers that limited their ability to implement these recommendations in routine practice (17). This aligns with a systematic review of physicians’ barriers to guideline-concordant LBP care, which conclude that implementation is often influenced by patient expectations, organisational constraints, time pressure, and access to appropriate services rather than a lack of professional knowledge alone (16). These barriers resemble those described by participants in our study. However, whereas Hall et al. (16) primarily focused on barriers to implementation, participants in our study also proposed a range of solutions aimed at addressing these challenges, including improved care pathways, greater involvement of allied health professionals, and broader societal initiatives. This difference may reflect the Future Workshop methodology, which explicitly encourages participants not only to identify problems but also to develop visions for future practice.

Several of the solutions proposed by our participants, including coordinated care pathways, patient education, and greater collaboration across professions and sectors, align with key components identified in contemporary models of care for LBP (31). However, our participants also proposed broader societal initiatives, such as public awareness campaigns, workplace interventions, and school-based education, which are less prominently represented in existing models of care. One possible explanation is that participants in our study not only considered how care should be organised but also reflected on the social and contextual factors that shape patients’ beliefs, expectations, and management of LBP before they enter the healthcare system.

Interestingly, participants rarely focused on educational initiatives aimed at healthcare professionals themselves. Instead, they predominantly advocated organisational changes, improved pathways, and greater support surrounding clinical practice. This perspective aligns with recent implementation research suggesting that improving LBP care requires more than education alone and depends on organisational support, implementation strategies, and adaptation to local contexts (32). Together, these findings suggest that participants were not only concerned with identifying components of high-quality care, but also with creating the organisational conditions necessary to support their implementation in routine practice.

### 4.2 Low back pain as a societal challenge

Participants frequently argued that improving the public understanding of LBP should be an important component of future management strategies. Proposed initiatives included national awareness campaigns, school-based education, and workplace interventions aimed at addressing misconceptions about back pain before individuals enter the healthcare system. This perspective is consistent with modern conceptualisations of LBP as a complex societal challenge shaped not only by healthcare, but also by occupational, educational, and social factors (33). Evidence further suggests that population-level campaigns can positively influence beliefs and attitudes towards back pain and contribute to reductions in disability-related outcomes (34,35). However, broader evidence on mass media campaigns indicates that their effectiveness often depends on the availability of supporting interventions and services, and that sustained behavioural change can be difficult to achieve through public messaging alone (36). Our participants did not describe awareness campaigns as a stand-alone solution, but rather as one component of a broader strategy that also included structured care pathways, workplace support, patient education, and improved access to relevant services. This alignment may increase the plausibility of participants’ proposals, as previous research suggests that public health campaigns are most effective when embedded within wider structural and organisational efforts to support behaviour change (36).

Notably, our participants did not perceive public awareness initiatives as a responsibility of general practice itself. Instead, they argued that such initiatives should be led by trusted national authorities and supported by public figures capable of reaching broad audiences. This perspective aligns with previous successful back pain campaigns, which relied on collaboration between healthcare organisations, public institutions, and media platforms to influence population-level beliefs and behaviours (34,35).

Furthermore, opportunities for public engagement have expanded through digital and social media platforms, potentially allowing public health messages about LBP to be tailored and disseminated to specific population groups through channels beyond traditional mass-media campaigns (37). However, as with traditional health campaigns, such approaches are likely to be most effective when embedded within broader strategies aimed at supporting behavioural change (37). While the effectiveness of such approaches in the context of LBP remains uncertain, participants’ proposals appear well aligned with contemporary communication opportunities and broader public health strategies.

### 4.3 Alternative models of care

Participants described alternative models of care that redistributed responsibility for LBP management across healthcare professionals and services. Suggested solutions included direct access to physiotherapy, greater involvement of non-medical staff and rehabilitation-oriented pathways. Similar approaches have been implemented internationally, where First Contact Physiotherapy and direct-access models allow patients with musculoskeletal conditions to access physiotherapy services without first consulting a GP and have shown high acceptability among both patients and healthcare professionals (38,39). A study suggests that direct access models may reduce the use of imaging and medication while improving access to appropriate care (40). Evaluations of these models emphasise the need for clearly defined pathways, effective communication, and agreement regarding professional roles (38), which closely mirrors our participants’ repeated calls for clearer responsibilities, better coordination, and more coherent patient pathways. Also, several of the organisational solutions proposed by participants resemble components of multidisciplinary models of care currently being developed and implemented internationally (32). This includes integrated rehabilitation pathways, patient education programmes, and enhanced collaboration between professions (32).

### 4.4 Patient expectations and evidence-based care

Participants identified patient expectations as a recurring challenge when attempting to provide guideline-concordant LBP care. Patients with LBP commonly seek healthcare to obtain a diagnosis, understand the cause of their symptoms, receive treatment options, and gain reassurance regarding their condition (41,42). Furthermore, patients frequently report wanting a clear explanation for their symptoms and guidance on what can be done to improve them (43). These findings support our participants’ experiences that many patients enter consultations expecting diagnostic clarification, treatment, or a clear management plan. At the same time, research suggests that these expectations may be more nuanced than healthcare professionals sometimes perceive. While patients often seek investigations, diagnoses, and treatment options, these expectations are frequently driven by a desire for certainty, explanation, validation, and reassurance rather than diagnostic imaging or medication alone (41,43). This interpretation is supported by studies demonstrating that patients highly value feeling listened to, taken seriously, and reassured during consultations about LBP (44). Consequently, the tension described by our participants may not simply reflect disagreement regarding imaging or medication, but rather the challenge of addressing patients’ need for understanding and certainty while simultaneously adhering to evidence-based recommendations. This process may involve ongoing negotiation between patient and clinician, where different understandings of pain, diagnosis, and appropriate management are discussed and reconciled during the clinical encounter. The findings therefore highlight communication, expectation management, and reassurance as central components of guideline-concordant LBP care. However, our participants argued that such expectations are shaped long before the clinical encounter, suggesting that efforts to improve LBP management should not focus solely on consultation-level communication but also on the broader societal and organisational factors that influence how people understand and respond to back pain.

### 4.5 Concluding reflections

Taken together, the findings suggest that healthcare professionals largely agree on the direction of future LBP-management. Rather than calling for additional medical interventions, our participants consistently described the need for organisational, societal, and structural changes that support the delivery of evidence-based care. These proposed solutions extended beyond the consultation room and included coordinated care pathways, broader involvement of healthcare professionals, public awareness initiatives, and greater collaboration across sectors.

If implemented, many of these proposals would imply a shift in how responsibility for LBP management is distributed. Instead of viewing LBP as a condition primary to be managed within general practice, our participants envisioned a model in which responsibility is shared across healthcare providers, municipalities, workplaces, educational settings and public institutions. Such a shift may create opportunities to better align healthcare delivery with contemporary understandings of LBP as a complex condition shaped by biological, psychological and social factors.

### 4.6 Strengths and limitations

A strength of this study was that participants were encouraged not only to identify challenges related to current LBP-management but also to develop, refine, and prioritise potential solutions. This extends beyond the descriptive focus of many qualitative studies and provided insights into how healthcare professionals envision future improvements to LBP care. The Future Workshop methodology is specifically designed to facilitate collaborative problem-solving through critical reflection on current practice and the development of future-oriented solutions (20,45). Furthermore, involving healthcare professionals working directly within everyday clinical practice may enhance the contextual relevance of proposed solutions, as consideration of context is highlighted as an important component in the Medical Research Council framework for the development and evaluation of complex interventions (46).

Another strength was the use of a pilot workshop prior to data collection. This enabled testing and refinement of the case vignette, workboards, workshop procedures, and facilitation approach before implementation in the main study. Pilot testing is recommended to identify practical challenges, improve study procedures, and enhance the feasibility of data collection methods before larger-scale implementation (47).

One limitation relates to the workshop methodology, where insights and future visions were generated through interaction and co-construction among participants. As a result, some perspectives may have been amplified, challenged, or refined through the group process, and the findings should be understood as collectively produced rather than independently generated accounts (48).

Participation was voluntary and may therefore have attracted healthcare professionals with a particular interest in LBP-management. While this introduces a potential selection bias, it may also be considered a strength. Within participatory and innovation-oriented approaches, individuals with a particular interest or experience in a given field are often regarded as valuable contributors because they are more likely to have reflected on existing challenges and potential solutions. Consequently, participants may have been especially well positioned to contribute ideas regarding future improvements to LBP-management (49).

### 4.7 Implications and future research

Future research should evaluate the feasibility, acceptability, and effectiveness of the solutions proposed by healthcare professionals. Future studies should investigate whether alternative models of care, public awareness initiatives, and structured patient pathways improve patient outcomes and support the implementation of guideline-concordant care. Furthermore, perspectives from patients, employers, municipalities, and other stakeholders should be explored to determine whether similar priorities emerge across groups.

An important contribution of this study is that it moves beyond the identification of barriers and highlights how healthcare professionals themselves envision future models of LBP care. The proposed solutions were not limited to changes within general practice, but extended to healthcare organisation, public awareness, workplaces, and education, suggesting that future efforts to improve LBP management may benefit from engaging stakeholders beyond healthcare alone.

## 5. CONCLUSION

GPs identified several opportunities for improving the management of LBP in Danish general practice. Suggested improvements extended beyond general practice alone and included municipalities, workplaces, educational settings, public authorities, and other healthcare professionals. Suggested solutions included structured care-packages, national information-campaigns and extended support for patients between consultation.

These findings suggest that future efforts to improve LBP management may depend less on developing new recommendations and more on creating the organisational, structural, and societal conditions required to support their implementation. Future initiatives should therefore consider how responsibility for LBP management can be shared across sectors and stakeholders to better support evidence-based care in routine practice.

## Supporting information

SRQR checklist

## Data Availability

All data produced in the present study are available upon reasonable request to the authors.

