## Appendix 1 for "Rethinking Low Back Pain Management: Perspectives from Danish General Practice - A Future Workshop Study"

### FUTURE WORKSHOP CASE

#### Woman fictional (H), 43 years old

H lives in a small, affluent town with her husband and their two children, aged 8 and 12. She has a close and supportive relationship with her husband and children, and the family spends much of their leisure time participating in activities together.

H works full-time as a healthcare assistant in a nursing home, where she has been employed for almost ten years. She has a good relationship with both her colleagues and management. Recently, her manager has noticed changes in H's mood and behaviour and has regularly asked her about these changes. H is usually sociable and enjoys participating in a monthly dinner-club and playing pétanque with friends twice a week, activities she has maintained for the past two years. She generally considers herself happy and well-functioning.

H now visits her general practitioner frustrated by worsening low back pain. The pain is located in the lower lumbar region and occasionally radiates into her left buttock. She describes a long history of intermittent low back pain, with symptoms occurring on and off for more than ten years. During the past 12 months, she has experienced approximately ten episodes of low back pain. Her current episode has lasted almost six weeks and has gradually worsened over the past four weeks.

H has previously consulted her GP regarding her back pain and was advised to use paracetamol and ibuprofen for symptom relief. In recent years, however, she has avoided seeking medical attention for her low back pain, as she feels she has not received sufficient help.

For today's consultation, H has brought a note containing several questions and concerns. Frustrated, she asks whether it is time to arrange an X-ray or another form of imaging of her back, stating that “it can’t be right that I have pain this often”. She quickly adds that her neighbour has been prescribed Tramadol for back pain with good effect and therefore requests a prescription herself.

Recently, H has noticed declining energy levels and reduced capacity to cope with everyday demands. At home, her husband has taken over all floor-cleaning tasks because she is concerned that these activities may aggravate her pain. She has not attended pétanque sessions with her friends for the past three weeks in an attempt to protect her back. Although she receives considerable support from her family and friends, she feels that they struggle to understand the nature of her pain and the impact it has on her daily life.

In addition, H feels pressured by her manager's questions about changes in her behaviour, as she worries about losing her job. She has experienced several periods of sickness absence due to low back pain, typically lasting from a few days to two weeks, and she is concerned about the consequences now that her symptoms have not improved as they usually do.

H reports having a balanced diet, being a non-smoker, and only consuming alcohol on special occasions. She acknowledges being somewhat overweight but does not usually consider herself physically limited. Recently, her sleep has been disturbed by pain, whereas she would normally describe her sleep as good.

Over the years, H has sought various treatments for her low back pain on her own initiative, including reflexology, acupuncture, and massage therapy. She finds it difficult to use her back confidently because a previous practitioner advised her to be cautious and to brace her trunk whenever bending forward or lifting heavy objects.
