## Appendix 2 for "Rethinking Low Back Pain Management: Perspectives from Danish General Practice - A Future Workshop Study"

### ACTION PLAN

*- A realistic action that contributes towards improvement.*

**ACTION**: ______________________________

______________________________

How would you position this action in relation to professional value and resource requirements?

| | |
|---|---|
| ↑ Professional value / quality | ↓ Resource requirement |
| ≈ Professional value / quality | ≈ Resource requirement |

Who will do what, when, and how?

**I**ndividual: ______________________________

______________________________

**G**roup: ______________________________

______________________________

**M**anagement: ______________________________

______________________________

**O**rganisation: ______________________________

______________________________

**E**xternal stakeholders/environment: ______________________________

______________________________
